# Hypertensive disorders of pregnancy and adverse maternal and offspring outcomes: A population-based cohort in five African and Asian countries

**DOI:** 10.64898/2026.12.10.26370155

**Authors:** Nazia Binte Ali, Arun Singh Jadaun, Longa Kaluba, Blair J. Wylie, Erin Oakley, Neeraj Sharma, Ashwini Kumar, Florence Aweyo, Harun Owuor, Nida S Yazdani, Fyezah Jehan, Mutale Sampa, Christopher N. Mores, Santosh Joseph Benjamin, Margaret P. Kasaro, Muhammad Imran Nisar, Sam Newton, Victor Akelo, Sarmila Mazumder, Wilbroad Mutale, Kwaku Poku Asante, M. Bridget Spelke, Zahra Hoodbhoy, Emily R. Smith, Christopher R Sudfeld, Anne George Cherian

**Affiliations:** Department of Global Health, George Washington University, Washington, D.C., United States; Implementation Science Domain, Society for Applied Studies, New Delhi, India; Department of Physiological Science, University of Zambia School of Medicine, Lusaka, Zambia; Department of Obstetrics and Gynecology, Beth Israel Deaconess Medical Center, Boston, M.A., United States; Center for Global Health Research, Kenya Medical Research Institute, Kisumu, Kenya; Department of Paediatrics and Child Health, The Aga Khan University, Karachi, Pakistan; Department of Epidemiology and Biostatistics, University of Zambia School of Public Health, Lusaka, Zambia; Obstetrics and Gynecology, Christian Medical College Vellore, Vellore, India; UNC Global Projects Zambia, Lusaka, Zambia; Kintampo Health Research Centre, Research and Development Division, Ghana Health Service, Kintampo, Ghana; Department of Health Policy and Management, University of Zambia School of Medicine, Lusaka, Zambia; Department of Obstetrics and Gynecology, University of North Carolina at Chapel Hill, Chapel Hill, N.C., United States; Department of Global Health and Population, Harvard T.H. Chan School of Public Health, Boston, USA

## Abstract

**Importance:** Hypertensive disorders of pregnancy (HDP) are a leading cause of maternal and perinatal morbidity. However, evidence on HDP burden, severity, and timing of onset in low- and middle-income countries (LMICs) is limited.

**Objective:** To estimate the prevalence of HDP and assess associations of HDP severity subtypes and timing of onset with adverse maternal and offspring outcomes in sub-Saharan Africa and South Asia.

**Design, Setting and Participants:** Population-based cohort study of 15,734 pregnant women enrolled <20 weeks’ gestation from sites in India, Pakistan, Ghana, Kenya, and Zambia.

**Exposures:** HDP severity subtypes (chronic hypertension, gestational hypertension, preeclampsia with and without severe features) and timing of onset of preeclampsia (early onset (<34 weeks) and late onset (≥34 weeks)).

**Main Outcomes and Measures:** Maternal outcomes were cesarean delivery, postpartum hemorrhage, anemia, and depression. Offspring outcomes were preterm birth, low birth weight, small for gestational age, stillbirth, and perinatal and neonatal death. Associations were estimated using multivariable-adjusted regression models.

**Results:** The prevalence of any HDP varied substantially across sites, from 4.5% in North India to 20.4% in Zambia. The risks of adverse maternal and perinatal outcomes increased with HDP severity and were highest for preeclampsia with severe features. Compared to no HDP, preeclampsia with severe features was associated nearly all adverse outcomes, including a greater risk of postpartum hemorrhage [RR: 1.89 (95% CI: 1.35, 2.63)], stillbirth [RR: 4.75 (95% CI: 2.56, 8.78)], perinatal mortality [RR: 3.92 (95% CI: 2.70, 5.68] and neonatal mortality [RR: 3.04 (95% CI: 2.10, 4.39)]. The absolute risk of perinatal mortality was 38.5% for early-onset preeclampsia compared with 6.0% with late-onset preeclampsia [RR: 6.36 (95% CI: 3.06, 13.23)]; with stronger magnitude in African [RR: 10.02 (95% CI: 5.06, 19.82)] as compared to Asian sites [RR: 2.64 (95% CI: 1.06, 6.62)].

**Conclusions:** In this multi-country population-based cohort study, HDP prevalence varied across settings, and all HDP subtypes were associated with adverse maternal and perinatal outcomes, particularly severe and early-onset preeclampsia. Public health approaches to prevent HDPs, identify high-risk pregnancies, slow disease progression, and strengthen care may improve maternal and offspring outcomes.

**Key Points:** *Question:* What is the prevalence of hypertensive disorders of pregnancy (HDP) in sub-Saharan Africa and South Asia, and how are severity and timing of onset associated with adverse maternal and offspring outcomes?

*Findings:* In this population-based cohort study of 15,734 pregnant women in India, Pakistan, Ghana, Kenya, and Zambia, all HDP severity subtypes (chronic hypertension, gestational hypertension and preeclampsia with or without severe features) were associated with adverse maternal and neonatal outcomes, with the greatest absolute risks for preeclampsia with severe features. Early-onset preeclampsia was associated with a 6-fold higher risk of perinatal mortality as compared to late-onset preeclampsia.

*Meaning:* Strategies to prevent HDP, identify high-risk pregnancies, and delay HDP progression may improve maternal and neonatal outcomes in LMIC settings.

## Introduction

Hypertensive disorders of pregnancy (HDP), including chronic hypertension, gestational hypertension, and preeclampsia with or without severe features, affect 5-10% of pregnancies globally and are estimated to contribute to ∼15% of maternal deaths.^1,2^ HDP is also a major cause of preterm birth, stillbirth, and neonatal mortality.^3^ Recent evidence suggests a 15% increase in global HDP incidence between 1990 and 2021, with a notable increase in low- and middle-income countries (LMICs).^4^ However, data on HDP prevalence from population-based studies in LMICs remain limited, making it difficult to assess differences across LMICs and accurately monitor risks over time.^4^

HDP are well-established risk factors for adverse maternal and perinatal outcomes: systematic reviews and meta-analyses have linked HDP to increased risks of maternal mortality, perinatal death, stillbirth, neonatal death, congenital malformations, preterm birth, low birth weight, small for gestational age, and neonatal intensive care unit admission.^3,5–7^ However, most evidence comes from hospital-based studies in high-income countries and has limited generalizability to LMICs, where socioeconomic conditions, lifestyle factors, and health systems differ.^4,8^ Moreover, inconsistent HDP definitions and reliance on assessment at the time of delivery have limited evidence from LMICs on how HDP severity and timing of onset relate to adverse maternal and offspring outcomes.^9–11^

In this study, we evaluated the burden of HDP in a population-based prospective pregnancy cohort study conducted in five sub-Saharan African and South Asian countries. We also examined the associations between HDP severity subtypes and timing of onset and adverse maternal and offspring outcomes. We further explored heterogeneity in the magnitude of these risks between African and Asian settings.

## Methods

### Study design

The Pregnancy Risk, Infant Surveillance, and Measurement Alliance (PRISMA) Maternal and Newborn Health study is a multisite, prospective, open-cohort study conducted in Africa (Ghana, Kenya, Zambia) and Asia (India and Pakistan). Details of the cohort design and methodology were published elsewhere.^12^ Pregnant participants were enrolled before 20 weeks of gestation and were followed up till 52 weeks postpartum. Across PRISMA sites, enrolment began in September 2022 in Pakistan, in November 2022 in Kenya, in December 2022 in Ghana and Zambia, in June 2023 in South India, and in December 2023 in North India. We included data from pregnancies enrolled till the end of October 2025 so that women and infants reached 28 days postpartum by September 2026. Participants who completed pregnancy outcomes and had HDP information available were included in this analysis.

### Data collection

Pregnant participants were evaluated at <20, 20, 28, 32, and 36 weeks of gestation, at labor and delivery, at 3 days, and 1, 4, 6, 26, and 52 weeks postpartum. Standardized data-collection tools and approaches were used across study sites to harmonize data. Sociodemographic, household assets, and lifestyle information were collected from maternal recall using structured, validated questionnaires. Ultrasound was conducted at enrolment to confirm a viable pregnancy and estimate gestational age. Blood pressure was measured three times at each antenatal and postnatal visit and up to five times during labor and delivery, following a standardized protocol. At each pregnancy visit, dipstick urinalysis was performed to assess urinary protein. Labor, delivery, and birth information was collected by direct observation when possible or abstracted from the medical record or maternal/provider recall within 72 hours of birth.

### Exposure and Outcomes

We used the average of three blood pressure measurements at each antenatal visit. Hypertension was defined as systolic blood pressure ≥140 mm Hg or diastolic blood pressure ≥90 mm Hg at two study visits or two measurements during a non-delivery hospitalization or during labor and delivery. Proteinuria was defined as a dipstick reading of 1+ or greater. Chronic hypertension was defined as hypertension recorded <20 weeks of gestation that was confirmed at a second study visit, clinical diagnosis, or current use of antihypertensive medications (<20 weeks). Gestational hypertension was defined as new-onset hypertension at or after 20 weeks of gestation. Preeclampsia without severe features was defined as hypertension with new-onset or worsening proteinuria for those with baseline proteinuria. Preeclampsia with severe features was defined as severe hypertension (systolic blood pressure ≥160 mm Hg or a diastolic blood pressure ≥110 mm Hg), eclampsia, hypertension with end-organ dysfunction, HELLP syndrome (hemolysis, elevated liver enzymes, and low platelet count), or preeclampsia accompanied by pulmonary edema, visual symptoms, severe headache, or severe epigastric pain. Early-onset preeclampsia was defined by onset of diagnosis <34 weeks gestation.^13^

Maternal outcomes analyzed in this study included preterm delivery (delivery <37 weeks of gestation, excluding pregnancy losses <20 weeks of gestation), cesarean section, postpartum hemorrhage (vaginal bleeding ≥ 500mL following birth or history of at least one procedure for postpartum hemorrhage management), maternal depression (Edinburgh Postnatal Depression Scale score >11), and maternal moderate to severe anemia (hemoglobin <10 g/dl) at the 6-week post-natal visit. Offspring outcomes included stillbirth (births ≥20 weeks of gestation without evidence of signs of life), neonatal death (death of a liveborn baby within 28 days of birth), perinatal death (stillbirth or death of a liveborn ≤ 7 days of birth), preterm birth (live birth <37 weeks of gestation), low birthweight (live birth <2500 grams), small for gestational age (live birth with <10^th^ percentile using the INTERGROWTH-21^st^ standards) and possible severe bacterial infection (PSBI) (defined using Integrated Management of Childhood Illness (IMCI) criteria within first 28 days of birth).^14,15^ Gestational age at birth was determined using the best obstetric estimate.^16^

### Statistical Analyses

We evaluated the prevalence of any HDP, HDP subtypes by severity, and the timing of preeclampsia onset, with or without severe features, by study site. We then produced relative risk (RR) and 95% confidence intervals (CIs) for the associations of HDP subtypes and timing of onset of pre-eclampsia with maternal and newborn outcomes using mixed-effects generalized linear models for the Poisson family with a log link, robust variance standard errors, and random effects for study sites and pregnant women to account for multiple gestation (**eFigure 1**). Multivariable models were adjustment for maternal age (<20 years, 20-34 years, 35+ years, missing), maternal education (≤10 years, >10 years of education, missing), maternal paid employment (yes/no/missing), early pregnancy maternal BMI (underweight (BMI<18.5), normal (BMI 18.5-24.9), overweight (BMI 25-30), obese (BMI>30), missing), maternal height <155 cm (yes/no/missing), household smoking status (yes/no/missing) and household wealth quintiles. We conducted a sensitivity analysis restricted to singleton pregnancies. Finally, we examined potential differences in the magnitude of risk (effect modification) of HDP subtypes and the timing of preeclampsia onset with adverse outcomes by study region (African and Asian sites) using interaction terms and the likelihood ratio test. Missing indicators were used if covariate missingness was>1%. Statistical analyses were performed using Stata 18.5 MP-Parallel Edition (StataCorp, College Station, TX, USA) and R version 4.6.1 software.

## Results

Of 17,005 pregnant participants enrolled in PRISMA through October 2025, we included 15,734 women with completed pregnancy outcomes and HDP information in this analysis (**eFigure 2**). At enrolment, 82% of participants were aged 20-34 years, 64% had ≤10 years of education, and 26% had paid employment (**Table 1**). Overall, 14% of participants were underweight, 22% overweight, and 10% obese at enrollment. Maternal education, employment, early pregnancy BMI, and household smoking status varied across study sites.

**Table 1.** Baseline characteristics of the analytic population (N=15,734)

|  | Ghana<br>(N=2345)<br>no. (%) | Kenya<br>(N=2373)<br>no. (%) | Zambia<br>(N=1562)<br>no. (%) | South India<br>(N=2254)<br>no. (%) | North India<br>(N=1941)<br>no. (%) | Pakistan<br>(N=5259)<br>no. (%) | Overall<br>(N=15,734)<br>no. (%) |
|---|---|---|---|---|---|---|---|
| Maternal age |  |  |  |  |  |  |  |
| <20 years | 211 (9.0) | 134 (5.6) | 141 (9.0) | 153 (6.8) | 208 (10.7) | 405 (7.7) | 1252 (7.9) |
| 20-34 years | 1749 (74.6) | 1987 (83.7) | 1182 (75.7) | 2019 (89.6) | 1711 (88.2) | 4226 (80.4) | 12874 (81.8) |
| 35+ years | 385 (16.4) | 252 (10.6) | 239 (15.3) | 82 (3.6) | 22 (1.1) | 626 (11.9) | 1606 (10.2) |
| Missing | 0 (0.0) | 0 (0.0) | 0 (0.0) | 0 (0.0) | 0 (0.0) | 2 (0.0) | 2 (0.0) |
| Mother attended 10 or fewer years of school | 1853 (79.0) | 865 (36.5) | 866 (55.4) | 470 (20.9) | 1024 (52.8) | 5041 (95.9) | 10119 (64.3) |
| Mother has paid employment | 1715 (73.1) | 1179 (49.7) | 283 (18.1) | 163 (7.2) | 80 (4.1) | 722 (13.7) | 4142 (26.3) |
| Early pregnancy body mass index (BMI) |  |  |  |  |  |  |  |
| Underweight (BMI <18.5) | 91 (3.9) | 110 (4.6) | 54 (3.5) | 290 (12.9) | 464 (23.9) | 1243 (23.6) | 2252 (14.3) |
| Normal (BMI 18.5-24.9) | 1589 (67.8) | 1385 (58.4) | 709 (45.4) | 1000 (44.6) | 1172 (60.4) | 2604 (49.5) | 8459 (53.8) |
| Overweight (BMI 25-30) | 510 (21.8) | 590 (24.9) | 455 (29.1) | 637 (28.3) | 252 (12.9) | 958 (18.2) | 3402 (21.6) |
| Obese (BMI >30) | 150 (6.4) | 288 (12.1) | 344 (22.0) | 327 (14.5) | 53 (2.7) | 453 (8.6) | 1615 (10.3) |
| Missing | 5 (0.2) | 0 (0.0) | 0 (0.0) | 0 (0.0) | 0 (0.0) | 1 (0.0) | 6 (0.0) |
| Maternal height <155 cm | 447 (19.1) | 217 (9.1) | 560 (35.9) | 1021 (45.3) | 1121 (57.8) | 2924 (55.6) | 6290 (39.9) |
| Household smoking | 130 (5.5) | 44 (1.9) | 141 (9.0) | 331 (14.7) | 1076 (55.4) | 1396 (26.5) | 3118 (19.8) |

Overall, the prevalence of HDP was 9.1%, with substantial variation across sites: 4.5% in North India, 5.5% in Ghana, 7.9% in Pakistan, 10.3% in Kenya, 10.6% in South India, and 20.4% in Zambia (**Figure 1 and eTable 1 (Supplemental file)**). Across sites, the prevalence of chronic hypertension was 1.3%, gestational hypertension 4.4%, preeclampsia without severe features 1.3%, and preeclampsia with severe features 2.0%. Zambia had the highest prevalence of preeclampsia with severe features at 6.1%, followed by Kenya (3.1%), South India (1.9%), Ghana (1.5%), North India (1.2%), and Pakistan (0.9%). Among 526 participants with preeclampsia (with or without severe features), 17% of the cases had early-onset disease before 34 weeks gestation (**eTable 1**). This proportion of preeclampsia cases that were early-onset was lowest in Kenya at 12.5% and highest in South India at 25.8%.

**Figure 1.**
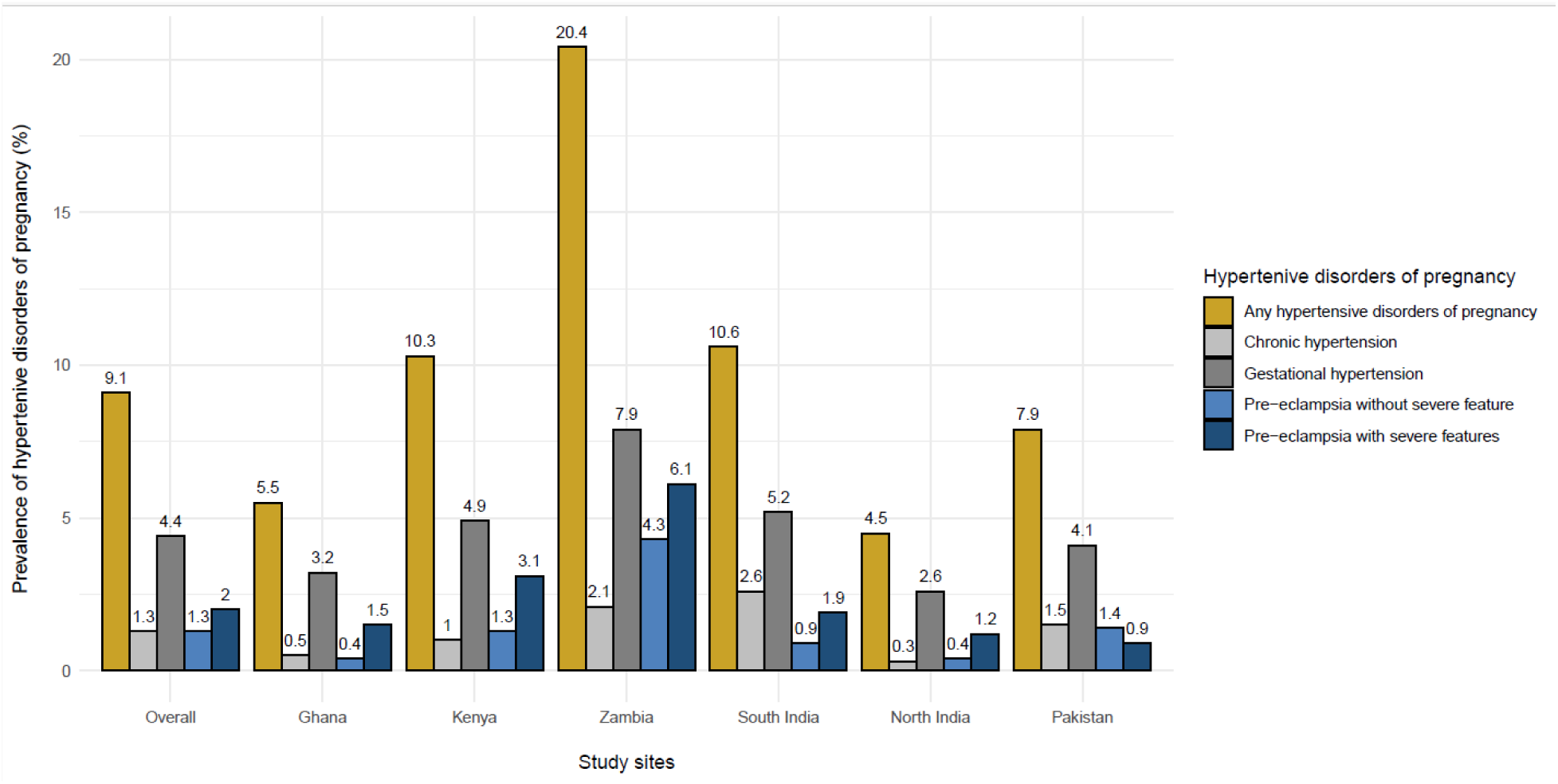
Distribution of severity of hypertensive disorders of pregnancy prevalence across PRISMA study sites (N=15,734).

All categories of HDP severity subtypes were associated with greater risks of at least some adverse maternal and child outcomes as compared to pregnancies not complicated by HDP, with stronger associations for more severe forms of HDP (**Figures 2 and 3**). Compared to no HDP, chronic hypertension was associated with increased risks of cesarean section [RR: 1.44 (95% CI: 1.15, 1.79)], postpartum hemorrhage [RR: 1.48 (95% CI: 1.05, 2.09)], stillbirth [RR: 2.22 (95% CI: 1.44, 3.42)], perinatal mortality [RR: 1.78 (95% CI: 1.16, 2.71)], preterm birth [RR: 1.73 (95%CI: 1.49, 1.99)] and low birthweight [RR: 1.36 (95%CI: 1.19, 1.55)] (**eTables 2-3**). Gestational hypertension was associated with higher risks of cesarean section [RR: 1.18 (95% CI: 1.02, 1.37)], stillbirth [RR: 1.83 (95% CI: 1.39, 2.41)], perinatal mortality [RR: 1.57 (95% CI: 1.24, 1.99)], low birth weight [RR: 1.39 (95% CI: 1.19, 1.62)] and small for gestational age [RR: 1.28 (95% CI: 1.13, 1.43)] compared to no HDP.

**Figure 2.**
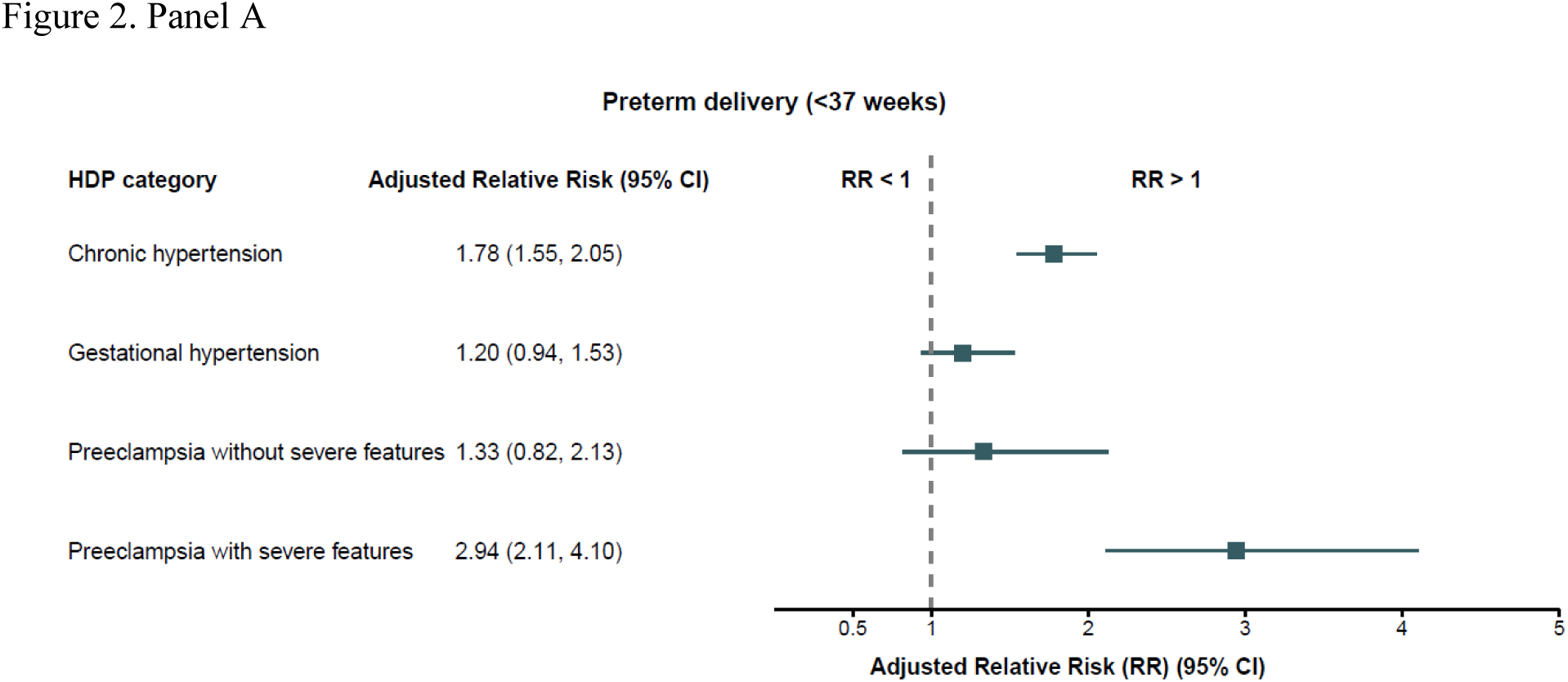
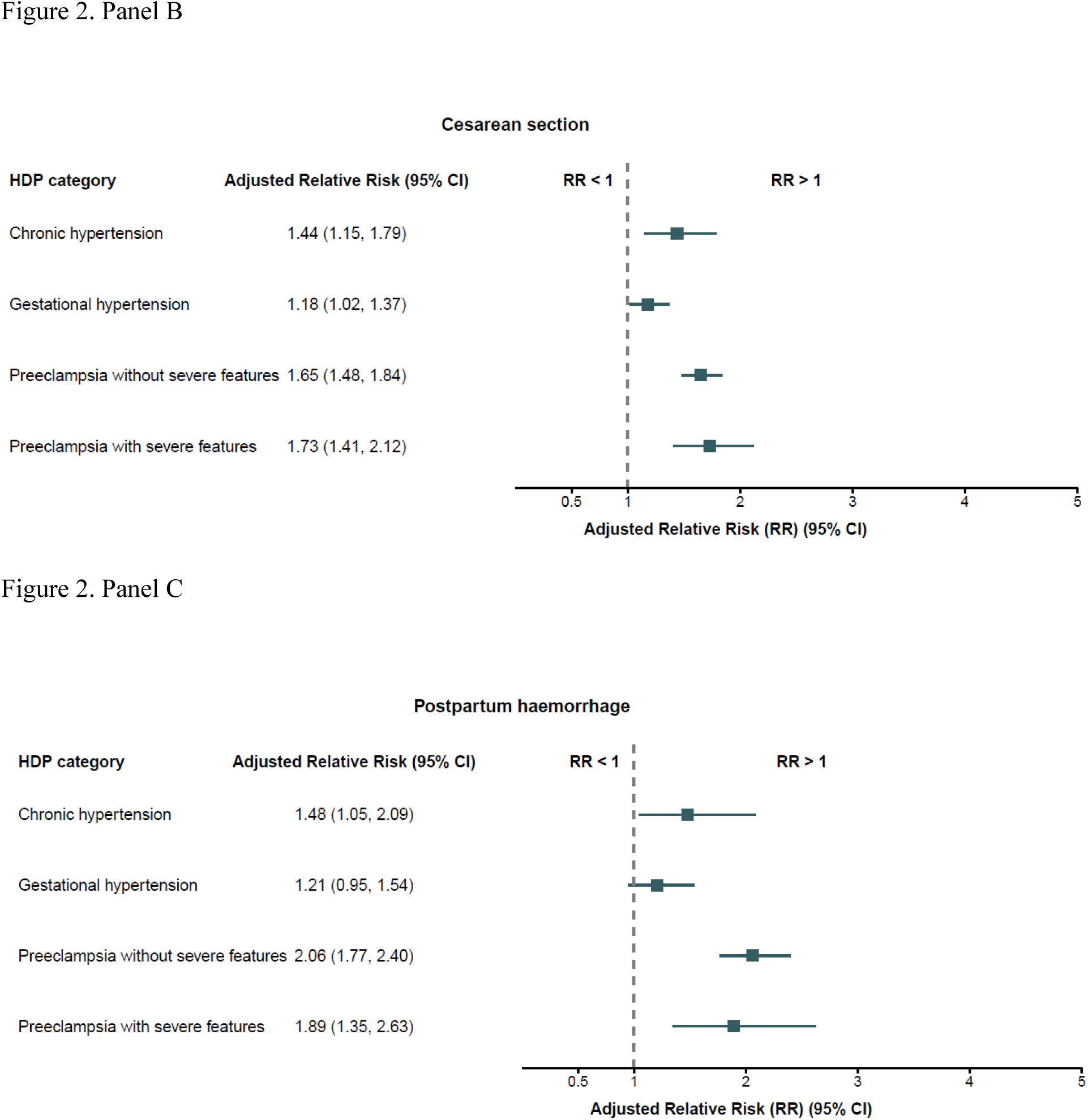
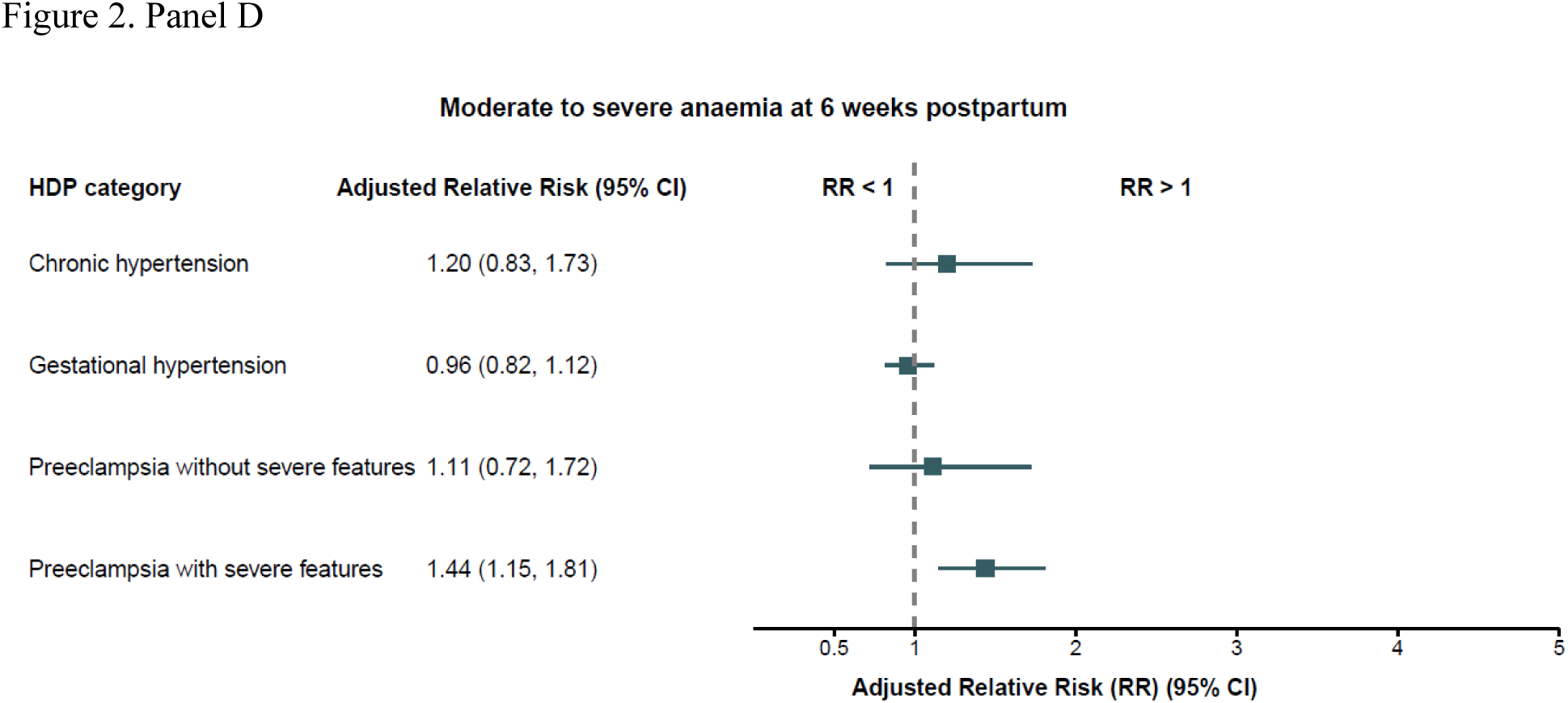
Forest plots for the associations between the severity of hypertensive disorders of pregnancy and maternal outcomes^a^. ^a^Reference group for these associations was no hypertensive disorders of pregnancy. Estimates are from mixed-effect generalized linear models for the Poisson family with log link, with robust variance standard error and random effects for study sites and pregnancy ID, adjusted for maternal age categories (<20 years, 20-34 years, 35+ years, missing), mother had 10 or less years of education (yes/no), mother has paid employment (yes/no/missing), early pregnancy mother’s nutritional status (underweight (BMI<18.5), normal (BMI 18.5-24.9), overweight (BMI 25-30), obese (BMI>30), missing), mother’s height <155 cm (yes/no/missing), household smoking status (yes/no/missing) and wealth quintiles.

**Figure 3.**
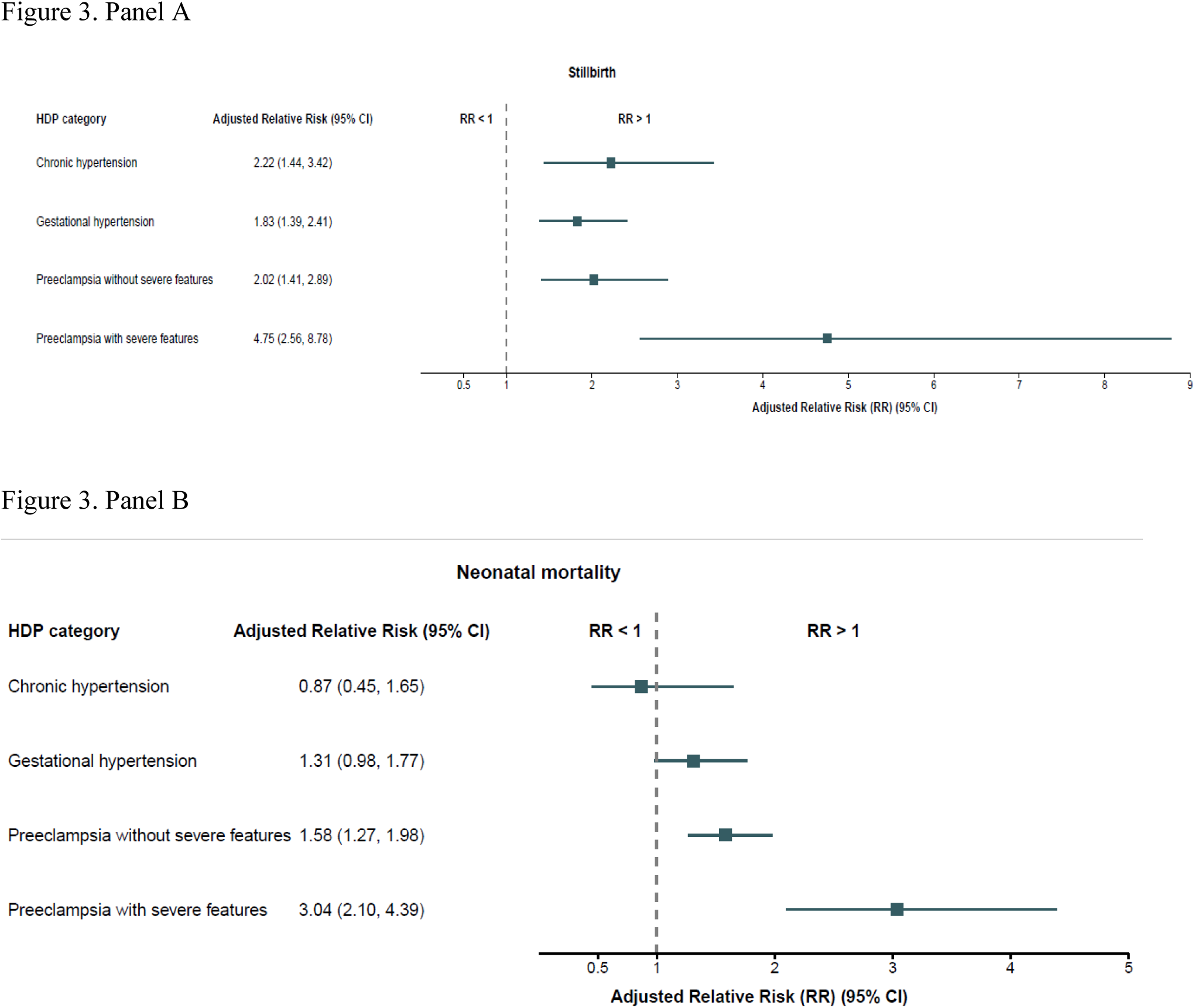
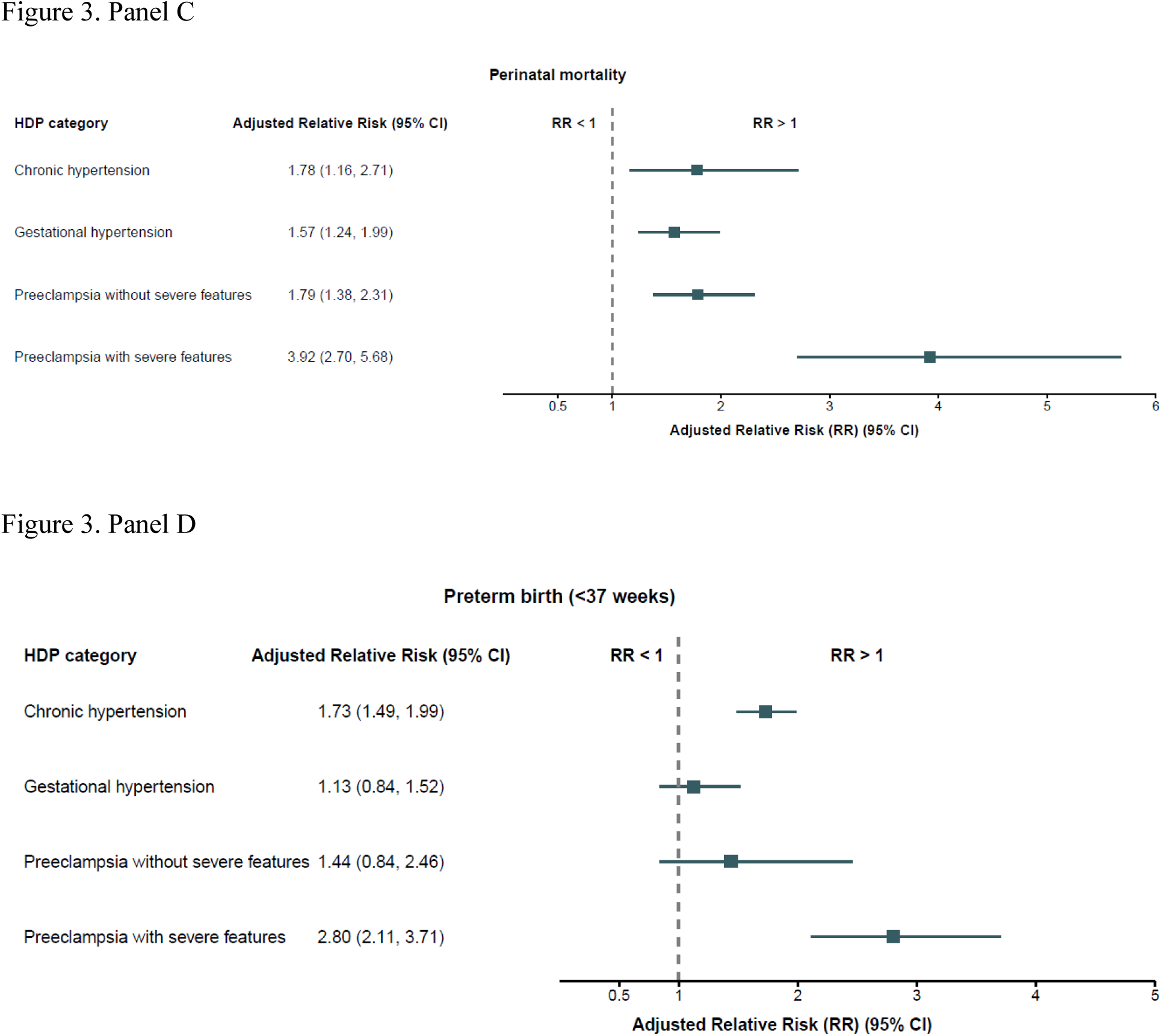
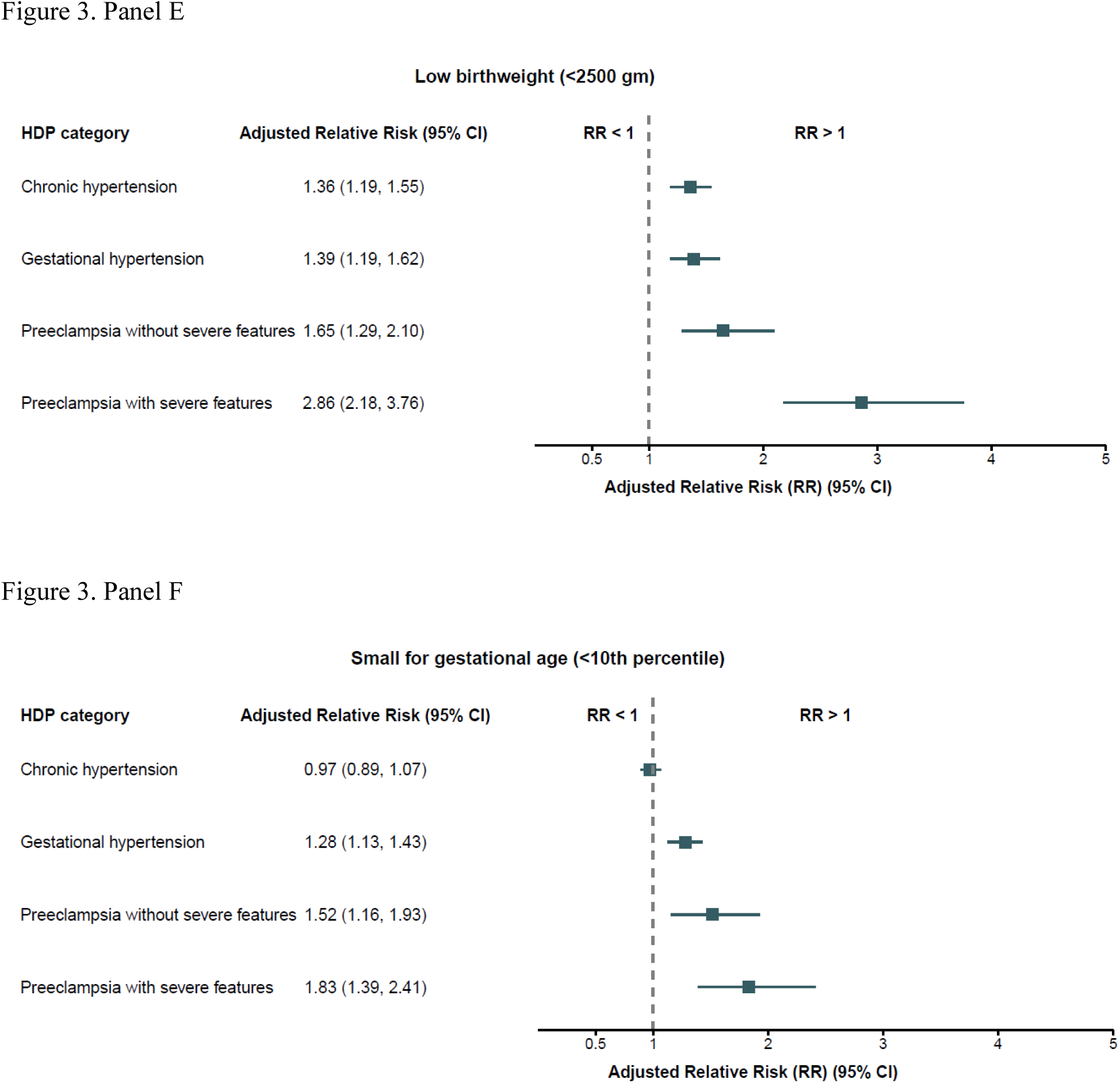
Forest plots for the associations between hypertensive disorders of pregnancy and perinatal and neonatal outcomes^a^. ^a^Reference group for these associations was no hypertensive disorders of pregnancy. Estimates are from mixed-effect generalized linear models for the Poisson family with log link, with robust variance standard error and random effects for study sites and pregnancy ID, adjusted for maternal age categories (<20 years, 20-34 years, 35+ years, missing), mother had 10 or less years of education (yes/no), mother has paid employment (yes/no/missing), early pregnancy mother’s nutritional status (underweight (BMI<18.5), normal (BMI 18.5-24.9), overweight (BMI 25-30), obese (BMI>30), missing), mother’s height <155 cm (yes/no/missing), household smoking status (yes/no/missing) and wealth quintiles.

Preeclampsia without severe features had increased risks of cesarean section [RR: 1.65 (95% CI: 1.48, 1.84)], postpartum hemorrhage [RR: 2.06 (95% CI: 1.77, 2.40)], stillbirth [RR: 2.02 (95% CI: 1.41, 2.89)], neonatal mortality [RR: 1.58 (95% CI: 1.27, 1.98)] perinatal mortality [RR: 1.79 (95% CI: 1.38, 2.31)], low birthweight [RR: 1.65 (95% CI: 1.29, 2.10)] and small for gestational age [RR: 1.52 (95% CI: 1.19, 1.93)] than noHDP (**eTables 2-3**). Preeclampsia with severe features was generally associated with a greater magnitude of risk of cesarean section [RR: 1.73 (95% CI: 1.41, 2.12)], postpartum hemorrhage [RR: 1.89 (95% CI: 1.35, 2.63)], postnatal maternal moderate to severe anemia [RR: 1.44 (95% CI: 1.15, 1.81)], stillbirth [RR: 4.75 (95% CI: 2.56, 8.78)], neonatal mortality [RR: 3.04 (95% CI: 2.10, 4.39)], perinatal mortality [RR: 3.92 (95% CI: 2.70, 5.68)], preterm birth [RR: 2.80 (95% CI: 2.11, 3.71)], low birthweight [RR: 2.86 (95% CI: 2.18, 3.76)] and small for gestational age [RR: 1.83 (95% CI: 1.39, 2.41)]. Sensitivity analyses of these HDP severity relationships, restricted to singleton mothers, showed similar results (**eTable 4**). Exploratory analyses comparing African and Asian sites showed significant heterogeneity in several associations, including for preterm delivery, preterm birth, and low birthweight (**eTables 5 and 6**). The magnitude of associations for HDP with these outcomes was larger in African sites than in Asian sites; preeclampsia with severe features had over three times the risk of preterm birth in African sites [RR: 3.52 (95% CI: 2.64, 4.69)] while the magnitude was closer to two times in Asian sites [RR: 2.30 (95% CI: 1.68, 3.16)].

The relationships between the timing of onset of preeclampsia and maternal and offspring outcomes are described in **Tables 2-3 and eTable 7**. Compared to late-onset preeclampsia, early-onset preeclampsia (<34 weeks) was associated with greater risks of stillbirth [RR: 7.28 (95% CI: 3.82, 13.85)], neonatal mortality [RR: 4.72 (95% CI: 1.69, 13.16)], perinatal mortality [RR: 6.36 (95% CI: 3.06, 13.23)], preterm birth [RR: 3.49 (95% CI: 2.41, 5.05)], and low birthweight [RR: 2.16 (95% CI: 1.57, 2.96)] (**Table 2**). Sensitivity analyses restricted to singleton mothers yielded consistent results (**eTable 7**). In exploratory analyses, we also observed evidence of regional heterogeneity; the magnitude of associations of early-onset preeclampsia with perinatal mortality and neonatal mortality was markedly stronger in African sites than in Asian sites [African sites perinatal mortality risk RR: 10.02 (95% CI: 5.06, 19.82)]; Asian sites [RR: 2.64 (95% CI: 1.06, 6.62) (**eTable 8**).

**Table 2.** Associations between the timing of onset of pre-eclampsia with or without severe features and maternal and offspring outcomes^a^.

|  | Early-onset<br><34 Weeks<br>n/N (%) | Late-onset<br>≥34 Weeks<br>n/N(%) | Multivariable adjusted relative risk (95% CI) (reference: late-onset)<sup>a</sup> | P value |
|---|---|---|---|---|
| Preterm delivery<br>(<37 weeks) | 69/91 (75.8) | 83/419 (19.8) | 3.91 (2.99, 5.12) | <0.001 |
| Cesarean section | 49/91 (53.8) | 201/419 (48.0) | 1.08 (0.81, 1.43) | 0.62 |
| Postpartum haemorrhage | 28/91 (30.8) | 118/419 (28.2) | 1.01 (0.73, 1.40) | 0.95 |
| Maternal moderate to severe anaemia at 6 weeks | 24/72 (33.3) | 78/369 (21.1) | 1.75 (1.20, 2.55) | <0.01 |
| Maternal depression at 6 weeks postpartum | 3/77 (3.9) | 6/372 (1.6) | 2.92 (0.55, 15.5) | 0.21 |
| Stillbirth | 28/97 (28.9) | 17/437 (3.9) | 7.28 (3.82, 13.85) | <0.001 |
| Neonatal mortality | 10/68 (14.7) | 12/418 (2.8) | 4.72 (1.69, 13.16) | <0.01 |
| Perinatal mortality (stillbirth or mortality of live birth < 7 days) | 37/96 (38.5) | 26/435 (6.0) | 6.36 (3.06, 13.23) | <0.001 |
| Preterm birth (<37 weeks) | 48/69 (69.6) | 85/420 (20.2) | 3.49 (2.41, 5.05) | <0.001 |
| Low birth weight<br>(<2500g) | 44/66 (66.7) | 128/412 (31.1) | 2.16 (1.57, 2.96) | <0.001 |
| Small for gestational age (<10th centile) | 27/66 (40.9) | 152/410 (37.1) | 1.17 (0.81, 1.69) | 0.41 |
| Possible severe bacterial infection | 7/62 (11.3) | 45/385 (11.7) | 0.97 (0.51, 1.89) | 0.95 |

<sup>a</sup>Estimates are from mixed-effect generalized linear models for the Poisson family with log link, with robust variance standard error and random effects for study sites and pegnancy ID, adjusted for maternal age categories (<20 years, 20-34 years, 35+ years, missing), mother had 10 or less years of education (yes/no), mother has paid employment (yes/no/missing), early pregnancy mother’s nutritional status (underweight (BMI<18.5), normal (BMI 18.5-24.9), overweight (BMI 25-30), obese (BMI>30), missing), mother’s height <155 cm (yes/no/missing), household smoking status (yes/no/missing) and wealth quintiles.

## Discussion

Our population-based prospective pregnancy cohort studies in five Asian and African countries found substantial variation in HDP prevalence, the distribution of severity subtypes and timing of onset between sites. All HDP subtypes were associated with an increased risk of adverse maternal and perinatal outcomes, and the strength of these associations increased with HDP severity. Early-onset preeclampsia had a greater risk of adverse perinatal outcomes as compared to late-onset disease. Heterogeneity analyses showed that the associations of HDP with adverse outcomes were generally stronger in African sites than in South Asian sites, most notably for perinatal and neonatal mortality.

HDP prevalence, subtype distribution, and timing of onset varied substantially across study sites. We observed the highest overall HDP prevalence in Zambia at 20.4%, driven by high risks of gestational hypertension and preeclampsia with severe features. Our prevalence estimate exceeds most facility-based estimates from sub-Saharan Africa^5^, including a study in Zambia.^17^ This difference likely reflects our prospective design with repeated blood pressure measurements during pregnancy and at delivery, which identified HDP cases that facility-based studies that assess women only at delivery would miss. Further, we found HDP prevalence differed between sites within India; the South India site had more than double the prevalence (10.6%) of the North India site (4.5%). This pattern broadly aligns with a previous meta-analysis of Indian studies reporting within-country heterogeneity with prevalences ranging from 5-17%.^18^ The higher HDP prevalence in Zambia and South India may reflect a greater burden of risk factors; in early pregnancy, 51% of women in Zambia and 43% in South India were overweight or obese compared with 16% in North India (the site with the lowest HDP prevalence).^19,20^ Other differences in maternal characteristics between populations (e.g., age, parity, genetics, comorbidities, and lifestyle factors) and clinical care, including HDP monitoring, treatment, and timing of delivery, may also contribute to between-context variations in HDP prevalence and severity.^2,8,21^

Although the association of HDP with adverse maternal and perinatal outcomes was expected, the magnitude of risk in our cohort was striking. Risks generally increased with HDP severity. In our cohort, preeclampsia with severe features was associated with a nearly fourfold risk of perinatal mortality compared with no HDP, which is consistent with the 4- to 8-fold risk reported in India and Tanzania cohort studies but roughly double the 2-fold risk reported in studies from high-income countries.^3,9^ The absolute risks in our cohort were also high; among pregnancies complicated by preeclampsia with severe features, the risk of stillbirth was 11% and neonatal mortality 5%, far exceeding the risks generally reported in high-income settings.^3^ These elevated absolute risks likely reflect inequalities in access to and quality of antenatal and emergency obstetric and newborn care, together with later detection and greater severity at diagnosis in LMICs compared to high-income settings.

We found that timing of preeclampsia onset was strongly associated with adverse maternal and perinatal outcomes, adding to the limited global evidence on these relationships.^9,13,22^ In our cohort, early-onset disease accounted for 17% of preeclampsia cases and carried a 39% risk of perinatal mortality, which was more than 6 times the risk of late-onset disease. In a population-based cohort study in the UK, early-onset disease accounted for 19% of the preeclampsia cases, with a 29% risk of perinatal mortality within this group.^22^ Preterm delivery, which was strongly linked to early-onset disease, is a leading risk factor for adverse offspring outcomes in LMICs.^23,24^ Mechanistic research suggests a distinct pathophysiology of placental insufficiency for early- and late-onset preeclampsia.^25–28^ Early-onset disease is associated with abnormal trophoblastic invasion and impaired spiral artery remodeling, leading to more severe placental insufficiency early in pregnancy, whereas late-onset preeclampsia appears more closely linked to maternal metabolic and cardiovascular risk factors.^24,25,28^

Importantly, our multi-site design also allowed us to evaluate regional differences in the magnitude of the associations between settings. The most pronounced regional difference was for early-onset preeclampsia and perinatal mortality. Compared with late-onset preeclampsia, early-onset disease was associated with a 10-fold risk of perinatal mortality at the African sites vs a 2.6-fold risk at the Asian sites. These differences may reflect regional variation in access and quality of specialized maternal and newborn care.^5,13,27,29^ Strengthening care pathways for women and for small and vulnerable newborns in sub-Saharan Africa may help close this survival gap.

### Strengths and Limitations

Our study has several strengths, including the use of a population-based prospective cohort from five South Asian and African countries, using similar methods to ascertain HDP and outcomes, which enables us to estimate and compare the prevalence of HDP, its severity subtypes, and timing of onset. However, our results should be interpreted in light of a few limitations. First, we recruited the pregnancy cohort from specific sites rather than nationally representative samples, so the findings may not be generalizable to regional or country levels. We also used visit-based measurement and had only one visit before 20 weeks’ gestation, which may have misclassified some chronic hypertension cases, particularly those with mild or transient hypertension. Differences in preterm birth and stillbirth by timing of onset of preeclampsia partly reflect the gestational age–based definition and should be interpreted as describing the risks experienced with early-onset disease rather than as effects of disease timing itself. Finally, associations with outcomes such as preterm delivery and cesarean section likely reflect, in part, clinical decisions, rather than the biological HDP disease process alone.

### Conclusions

While the association of HDPs with adverse outcomes was not unexpected, the high absolute and relative risks we observed were striking and underscore the need to prevent HDPs, identify high-risk pregnancies early, slow progression to more severe disease, and strengthen maternal and newborn care. Future research should evaluate clinical risk-prediction tools and novel diagnostics to improve early identification of women at risk of HDP, particularly early-onset preeclampsia.^24,30–32^ Implementation research is also needed to identify effective strategies for scaling up interventions in LMICs where the burden of HDP-related maternal and offspring morbidity and mortality is highest.

## Acknowledgements

We thank project staff for their contributions to study implementation. We are also grateful to the mothers and children without whom the study would not be possible. The conclusions and opinions expressed in this work are those of the author(s) alone and shall not be attributed to the Foundation. Under the grant conditions of the Foundation, a Creative Commons Attribution 4.0 License has already been assigned to the Author Accepted Manuscript version that might arise from this submission. Please note works submitted as a preprint have not undergone a peer review process.

## Funding

PRISMA consortium was funded by Bill and Melinda Gates Foundation grant number [INV-002220 and INV-037626 to KPA and SN; INV-003601 to VA; INV-043092 to SB; INV-057220 to ZH; INV-057218 to MPK; K01TW012426 NIH/FIC to MBS; INV-041999 and INV-031954 to ERS; INV-060797 to CM; and INV-057223 to SM and INV-062744 to KAD]. The funders provided input on the study design but had no role in the decision to publish or in preparing the manuscript.

## Competing interests

Authors declared no conflict of interest.

## Data availability plan

To protect participants’ privacy and confidentiality, the data are not publicly available, but may be obtained from the PRISMA consortium upon reasonable request.

## Ethical approval

The study protocols were reviewed and approved by the following institutional review board (IRB) and ethical review committee (ERC): Ghana (Ghana Health Service ERC (019/09/20) and Kintampo Health Research Centre Institutional Ethics Committee (KHRCIEC/2020-17)); Kenya (KEMRI Scientific and Ethics Review Unit (KEMRI/RES/7/3/1); Liverpool School of Tropical Medicine Ethics Committee (RGETEM044); County Government of Kisumu Department of Health (IERC.1B/<u>VOL.II/549/21</u>) and Republic of Kenya National Commission for Science, Technology, and Innovation: (NACOSTI-P-22-16990)); Zambia (University of North Carolina Chapel Hill Office of Human Research Ethics (356795) and University of Zambia Biomedical Research Ethics Committee (016-04-14)); Pakistan (The Aga Khan University ERC (2022-5920-22763) and Pakistan National Institutes of Health, National Bioethics Committee (4-87/NBC-588/22/187); India (Office of Research, Christian Medical College, Vellore, India (IRB14553); ERC, Society for Applied Studies, New Delhi (SAS/ERC/ReMAPPStudy/2022) and Government of India, Department of Health Research: EC/NEW/INST/2022/DL/0140)); and the United States (The George Washington University IRB (NCR224396); Columbia University IRB (IRB-AAAU7504); Harvard University IRB (IRB23-1093) and The University of Alabama at Birmingham IRB (IRB-300013081)). Informed consent was obtained from all eligible participants in the local language at enrolment.

## Supplemental Files

*eFigure 1. Directed acyclic graph for the associations between hypertensive disorder of pregnancy and maternal, perinatal, and newborn outcomes*

*eFigure 2. Study flow chart*

*eTable 1. Distribution of hypertensive disorder of pregnancy by severity, by timing of onset of preeclampsia, and by study sites*

*eTable 2. Associations between hypertensive disorders of pregnancy and maternal outcomes*

*eTable 3. Associations between hypertensive disorders of pregnancy and perinatal and newborn outcomes*

*eTable 4. Sensitivity analyses for the associations between hypertensive disorders of pregnancy and maternal and newborn outcomes among singleton pregnancies*

*eTable 5. Effect modifications for the associations between hypertensive disorders of pregnancy and maternal outcomes by Asian and African sites*

*eTable 6. Effect modifications for the associations between hypertensive disorders of pregnancy and perinatal and newborn outcomes by Asian and African sites*

*eTable 7. Sensitivity analyses for the associations between the timing of onset of pre-eclampsia (with or without severe features) and maternal, perinatal, and newborn outcomes among singleton pregnancies*

*eTable 8. Effect modifications for the associations between the timing of onset of pre-eclampsia with or without severe features with maternal, perinatal, and newborn outcomes by Asian and African sites*

## Notes

### Competing Interest Statement

The authors have declared no competing interest.

### Clinical Protocols

https://bmjopen.bmj.com/content/16/1/e104512

### Author Declarations

The study protocols were reviewed and approved by the following institutional review board (IRB) and ethical review committee (ERC): Ghana (Ghana Health Service ERC (019/09/20) and Kintampo Health Research Centre Institutional Ethics Committee (KHRCIEC/2020-17)); Kenya (KEMRI Scientific and Ethics Review Unit (KEMRI/RES/7/3/1); Liverpool School of Tropical Medicine Ethics Committee (RGETEM044); County Government of Kisumu Department of Health (IERC.1B/VOL.II/549/21) and Republic of Kenya National Commission for Science, Technology, and Innovation: (NACOSTI-P-22-16990)); Zambia (University of North Carolina Chapel Hill Office of Human Research Ethics (356795) and University of Zambia Biomedical Research Ethics Committee (016-04-14)); Pakistan (The Aga Khan University ERC (2022-5920-22763) and Pakistan National Institutes of Health, National Bioethics Committee (4-87/NBC-588/22/187); India (Office of Research, Christian Medical College, Vellore, India (IRB14553); ERC, Society for Applied Studies, New Delhi (SAS/ERC/ReMAPPStudy/2022) and Government of India, Department of Health Research: EC/NEW/INST/2022/DL/0140)); and the United States (The George Washington University IRB (NCR224396); Columbia University IRB (IRB-AAAU7504); Harvard University IRB (IRB23-1093) and The University of Alabama at Birmingham IRB (IRB-300013081)). Informed consent was obtained from all eligible participants in the local language at enrolment.

## References

1. Say L, Chou D, Gemmill A, et al. Global causes of maternal death: a WHO systematic analysis. Lancet Glob Health. 2014;2(6):e323–e333.

2. Hutcheon JA, Lisonkova S, Joseph KS. Epidemiology of pre-eclampsia and the other hypertensive disorders of pregnancy. Best Pract Res Clin Obstet Gynaecol. 2011;25(4):391–403.

3. Li F, Wang T, Chen L, Zhang S, Chen L, Qin J. Adverse pregnancy outcomes among mothers with hypertensive disorders in pregnancy: A meta-analysis of cohort studies. Pregnancy Hypertens. 2021;24:107–117.

4. Sun S, Li W, Zhang X, Aziz AUR, Zhang N. Trends in global and regional incidence and prevalence of hypertensive disordersin pregnancy (1990-2021): an age-period-cohort analysis. Sci Rep. 2025;15(1):1513.

5. Gemechu KS, Assefa N, Mengistie B. Prevalence of hypertensive disorders of pregnancy and pregnancy outcomes in Sub-Saharan Africa: A systematic review and meta-analysis. Womens Health. 2020;16:1745506520973105.

6. Qiang Y, Xiaoli D, Nawsherwan, Lihua Q. Prevalence, incidence, and temporal trend of hypertensive disorders of pregnancy and its association with adverse perinatal outcomes in high and low-middle income countries: A narrative review. Iran J Public Health. 2025;54(4):701–709.

7. Pinheiro TV, Brunetto S, Ramos JGL, Bernardi JR, Goldani MZ. Hypertensive disorders during pregnancy and health outcomes in the offspring: a systematic review. J Dev Orig Health Dis. 2016;7(4):391–407.

8. Wang W, Xie X, Yuan T, et al. Epidemiological trends of maternal hypertensive disorders of pregnancy at the global, regional, and national levels: a population-based study. BMC Pregnancy Childbirth. 2021;21(1):364.

9. Pembe AB, Dwarkanath P, Kikula A, et al. Hypertensive disorders of pregnancy and perinatal outcomes: two prospective cohort studies of nulliparous women in India and Tanzania. BMJ Glob Health. 2025;10(7):e016339.

10. Kirk K, Warren C. “What’s in a name?”: Exploring inconsistent and contradictory definitions and clinical guidelines for hypertensive disorders of pregnancy from published literature from Nigeria and Bangladesh. J Glob Health. 2020;10(1):010306.

11. Johnston A, Dancey SR, Tseung V, et al. Systematic review of validated case definitions to identify hypertensive disorders of pregnancy in administrative healthcare databases. Open Heart. 2023;10(2):e002151.

12. Pregnancy Risk, Infant Surveillance, and Measurement Alliance (PRISMA) Investigators. Pregnancy Risk, Infant Surveillance, and Measurement Alliance (PRISMA) Maternal and Newborn Health Study: protocol for a multisite, prospective, open cohort study of pregnancy and postpartum health outcomes in South Asia and sub-Saharan Africa. BMJ Open. 2026;16(1):e104512.

13. Lisonkova S, Joseph KS. Incidence of preeclampsia: risk factors and outcomes associated with early-versus late-onset disease. American journal of obstetrics and gynecology. 2013;209(6):544–e1.

14. Villar J, Cheikh Ismail L, Victora CG, et al. International standards for newborn weight, length, and head circumference by gestational age and sex: the Newborn Cross-Sectional Study of the INTERGROWTH-21st Project. Lancet. 2014;384(9946):857–868.

15. Bhura M, Ariff S, Qazi SA, et al. Evaluating implementation of “management of Possible Serious Bacterial Infection (PSBI) when referral is not feasible” in primary health care facilities in Sindh province, Pakistan. PLoS One. 2020;15(10):e0240688.

16. Dwarkanath P, Muhihi A, Sudfeld CR, et al. Non-inferiority of low-dose compared to standard high-dose calcium supplementation in pregnancy: study protocol for two randomized, parallel group, non-inferiority trials in India and Tanzania. Trials. 2021;22:1–12.

17. Chakulya M, Chisompola D, Hatwiko H, et al. Prevalence of hypertensive disorders of pregnancy and associated birth outcomes among adolescent mothers at a tertiary hospital in Zambia: A retrospective cross-sectional study. Int J Hypertens. 2026;2026(1):9947103.

18. Dhinwa M, Gawande K, Jha N, Anjali M, Bhadoria AS, Sinha S. Prevalence of hypertensive disorders of pregnancy in India: a systematic review and meta-analysis. Journal of Medical Evidence. 2021;2(2):105–112.

19. Sun M, Gao M, Luo M, et al. Impact of multiple obesity metrics on hypertensive disorders of pregnancy: a meta-analysis and Mendelian randomisation study. Heart. 2024;110(20):1216–1222.

20. Gasse C, Boutin A, Demers S, Chaillet N, Bujold E. Body mass index and the risk of hypertensive disorders of pregnancy: the great obstetrical syndromes (GOS) study. J Matern Fetal Neonatal Med. 2019;32(7):1063–1068.

21. Wu X, Sha J, Yin Q, Gu Y, He X. Global burden of hypertensive heart disease and attributable risk factors, 1990-2021: insights from the global burden of disease study 2021. Sci Rep. 2025;15(1):14594.

22. von Dadelszen P, Syngelaki A, Akolekar R, Magee LA, Nicolaides KH. Preterm and term pre-eclampsia: Relative burdens of maternal and perinatal complications. BJOG. 2023;130(5):524–530.

23. Bernardes TP, Zwertbroek EF, Broekhuijsen K, et al. Delivery or expectant management for prevention of adverse maternal and neonatal outcomes in hypertensive disorders of pregnancy: an individual participant data meta-analysis: Pregnancy hypertension: immediate versus deferred delivery. Ultrasound Obstet Gynecol. 2019;53(4):443–453.

24. Phipps EA, Thadhani R, Benzing T, Karumanchi SA. Pre-eclampsia: pathogenesis, novel diagnostics and therapies. Nat Rev Nephrol. 2019;15(5):275–289.

25. Staff A. C. The two-stage placental model of preeclampsia: An update. Journal of reproductive immunology. 2019;134:1–10.

26. Redman CW, Sargent IL. Latest advances in understanding preeclampsia. Science. 2005;308(5728):1592–1594.

27. Steegers EAP, von Dadelszen P, Duvekot JJ, Pijnenborg R. Pre-eclampsia. Lancet. 2010;376(9741):631–644.

28. Burton GJ, Redman CW, Roberts JM, Moffett A. Pre-eclampsia: pathophysiology and clinical implications. BMJ. 2019;366:l2381.

29. Gage A, Conrad M, Knight M, et al. Measuring antenatal care timing and content across 131 low-income and middle-income countries, 1995-2023: a systematic analysis of trends. Lancet Glob Health. 2026;14(5):e702–e713.

30. Mol BWJ, Roberts CT, Thangaratinam S, Magee LA, de Groot CJM, Hofmeyr GJ. Pre-eclampsia. Lancet. 2016;387(10022):999–1011.

31. MacDonald TM, Walker SP, Hannan NJ, Tong S, Kaitu’u-Lino TJ. Clinical tools and biomarkers to predict preeclampsia. EBioMedicine. 2022;75(103780):103780.

32. Thadhani R, Lemoine E, Rana S, et al. Circulating angiogenic factor levels in hypertensive disorders of pregnancy. NEJM Evid. 2022;1(12):EVIDoa2200161.

