## Supplemental File for "Hypertensive disorders of pregnancy and adverse maternal and offspring outcomes: A population-based cohort in five African and Asian countries"

**eFigure 1.** Directed acyclic graph for the associations between hypertensive disorders of pregnancy and maternal, perinatal and neonatal outcomes

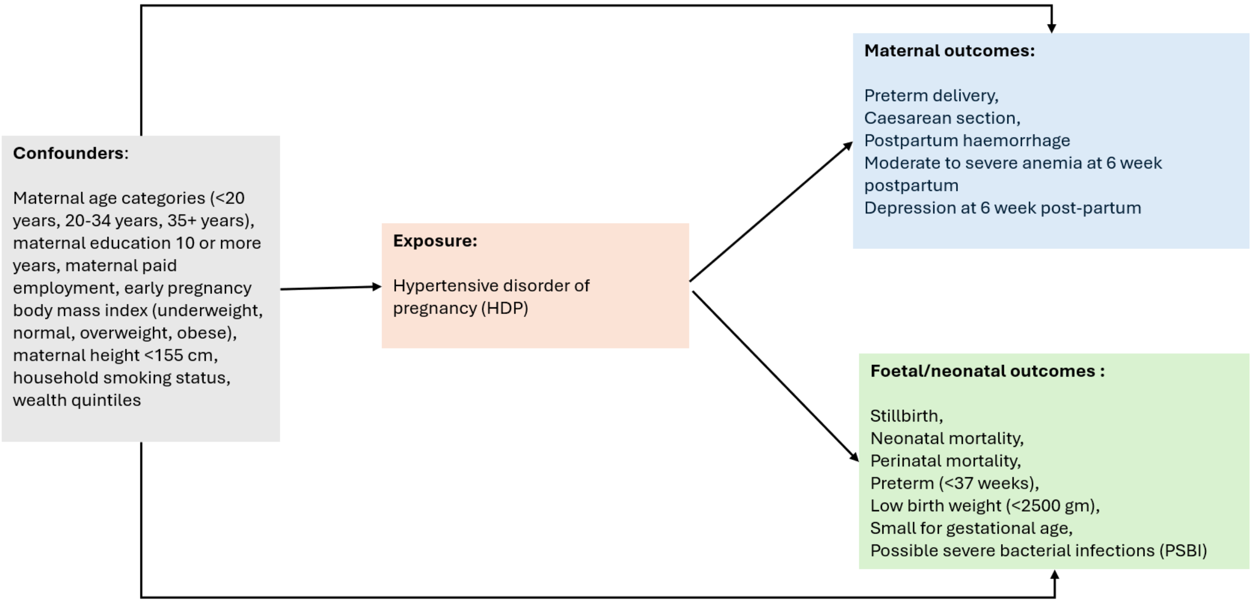

**eFigure 2.** Study flow chart

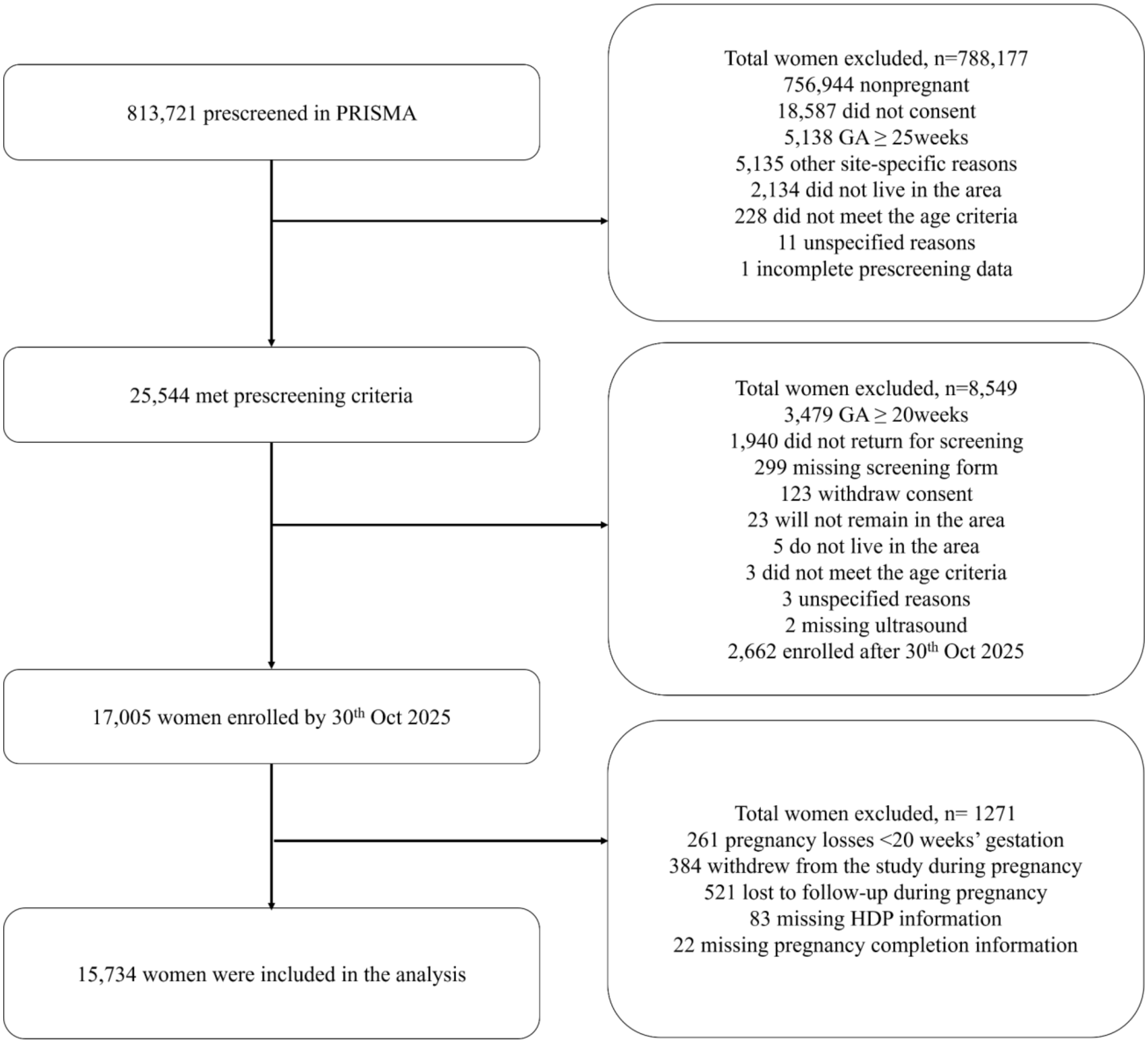

**eTable 1.** Distribution of hypertensive disorders of pregnancy by severity, by timing of onset of preeclampsia, and by study sites

| | Ghana<br>n/N (%) | Kenya<br>n/N (%) | Zambia<br>n/N (%) | South India<br>n/N (%) | North India<br>n/N (%) | Pakistan<br>n/N (%) | Overall<br>n/N (%) |
| --- | --- | --- | --- | --- | --- | --- | --- |
| Any hypertensive disorder of pregnancy (HDP) | 130/2345 (5.5) | 244/2373 (10.3) | 319/1562 (20.4) | 240/2254 (10.6) | 87/1941 (4.5) | 415/5259 (7.9) | 1435/15734(9.1) |
| HDP category by severity | | | | | | | |
| Chronic hypertension | 11/2345 (0.5) | 23/2373 (1.0) | 33/1562 (2.1) | 59/2254 (2.6) | 6/1941 (0.3) | 79/5259 (1.5) | 211/15734 (1.3) |
| Gestational hypertension | 74/2345 (3.2) | 117/2373 (4.9) | 123/1562 (7.9) | 118/2254 (5.2) | 50/1941 (2.6) | 215/5259 (4.1) | 697/15734 (4.4) |
| Pre-eclampsia (PE) without severe features | 9/2345 (0.4) | 31/2373 (1.3) | 67/1562 (4.3) | 21/2254 (0.9) | 7/1941 (0.4) | 76/5259 (1.4) | 211/15734 (1.3) |
| PE with severe features | 36/2345 (1.5) | 73/2373 (3.1) | 96/1562 (6.1) | 42/2254 (1.9) | 24/1941 (1.2) | 45/5259 (0.9) | 316/15734 (2.0) |
| Timing of the PE onset with or without severe features | | | | | | | |
| <34 wks of gestation | 7/45 (15.6) | 13/104 (12.5) | 29/163 (17.8) | 16/62 (25.8) | 5/31 (16.1) | 21/121 (17.4) | 91/526 (17.3) |
| ≥34 wks of gestation | 37/45 (82.2) | 87/104 (83.7) | 133/163 (81.6) | 43/62 (69.4) | 25/31 (80.7) | 94/121 (77.7) | 419/526 (79.7) |
| Postpartum | 1/45 (2.2) | 4/104 (3.8) | 1/163 (0.6) | 3/62 (4.8) | 1/31 (3.2) | 6/121 (4.9) | 16/526 (3.0) |

**eTable 2.** Associations between hypertensive disorders of pregnancy with maternal outcomes [a]

| | No hypertensive disorders of pregnancy (HDP) | Chronic hypertension only | Gestational hypertension | Pre-eclampsia (PE) without severe features (new onset or superimposed) | PE with severe features |
| --- | --- | --- | --- | --- | --- |
| **Pre-term delivery (<37 weeks)** | | | | | |
| n/N (%) | 2064/14294 (14.4) | 54/211 (25.6) | 116/697 (16.6) | 42/211 (19.9) | 114/316 (36.1) |
| Multivariable adjusted relative risk[b] | Ref | 1.78 (1.55, 2.05) | 1.20 (0.94, 1.53) | 1.33 (0.82, 2.13) | 2.94 (2.11, 4.10) |
| P values | | <0.001 | 0.064 | 0.25 | <0.001 |
| **Cesarean section** | | | | | |
| n/N (%) | 3431/14277 (24.0) | 100/210 (47.6) | 229/697 (32.9) | 109/211 (51.7) | 150/316 (47.5) |
| Multivariable adjusted relative risk[b] | Ref | 1.44 (1.15, 1.79) | 1.18 (1.02, 1.37) | 1.65 (1.48, 1.84) | 1.73 (1.41, 2.12) |
| P values | | <0.001 | 0.03 | <0.001 | <0.001 |
| **Post-partum haemorrhage** | | | | | |
| n/N (%) | 1668/14284 (11.7) | 52/211 (24.6) | 117/697 (16.8) | 62/211 (29.4) | 87/316 (27.5) |
| Multivariable adjusted relative risk[b] | Ref | 1.48 (1.05, 2.09) | 1.21 (0.95, 1.54) | 2.06 (1.77, 2.40) | 1.89 (1.35, 2.63) |
| P values | | 0.03 | 0.12 | <0.001 | <0.001 |
| **Moderate to severe anaemia at 6 weeks** | | | | | |
| n/N(%) | 2388/12832 (18.6) | 31/198 (15.6) | 100/612 (16.3) | 32/182 (17.6) | 71/274 (25.9) |
| Multivariable adjusted relative risk[b] | Ref | 1.20 (0.83, 1.73) | 0.96 (0.82, 1.12) | 1.11 (0.72, 1.72) | 1.44 (1.15, 1.81) |
| P values | | 0.32 | 0.57 | 0.63 | <0.01 |
| **Depression at 6 weeks** | | | | | |
| n/N(%) | 231/12940 (1.8) | 3/192 (1.6) | 9/618 (1.5) | 3/184 (1.6) | 6/281 (2.1) |
| Multivariable adjusted relative risk[b] | Ref | 1.08 (0.57, 2.06) | 0.90 (0.47, 1.74) | 1.29 (0.59, 2.83) | 1.50 (0.69, 3.26) |
| P values | | 0.81 | 0.76 | 0.53 | 0.31 |

[a]The analytic population was defined as women enrolled in PRISMA till 30th October 2025 who had completed pregnancy outcomes after 20 weeks of gestation and had HDP information available. Within the analytic population, we assessed preterm delivery among completed pregnancies with available gestational age at birth data; cesarean section among completed pregnancies with available mode of delivery information; postpartum hemorrhage, moderate to severe anemia, and depression were assessed among women who were followed for 6 weeks postpartum and for whom respective outcome information was available.

[b]Estimates are from mixed-effect generalized linear models for the Poisson family with log link, with robust variance standard error and random effect for sites and pregnancy ID, adjusted for maternal age categories (<20 years, 20-34 years, 35+ years, missing), mother had 10 or less years of education (yes/no), mother has paid employment (yes/no/missing), early pregnancy mother’s nutritional status (underweight (BMI<18.5), normal (BMI 18.5-24.9), overweight (BMI 25-30), obese (BMI>30), missing), mother’s height <155 cm (yes/no/missing), household smoking status (yes/no/missing) and wealth quintiles.

**eTable 3.** Associations between hypertensive disorders of pregnancy and perinatal and neonatal outcomes

| | No HDP | Chronic hypertension only | Gestational hypertension | Pre-eclampsia (PE) without severe features | PE with severe features |
|---|---|---|---|---|---|
| **Still birth** | | | | | |
| n/N (%) | 321/14507 (2.2) | 11/217 (5.1) | 29/713 (4.1) | 10/223 (4.5) | 35/328 (10.7) |
| Multivariable adjusted relative risk[b] | Ref | 2.22 (1.44, 3.42) | 1.83 (1.39, 2.41) | 2.02 (1.41, 2.89) | 4.75 (2.56, 8.78) |
| P values | | <0.001 | <0.001 | <0.001 | <0.001 |
| **Neonatal mortality** | | | | | |
| n/N (%) | 299/14148 (2.1) | 4/206 (1.9) | 18/679 (2.7) | 8/210 (3.8) | 15/293 (5.1) |
| Multivariable adjusted relative risk[b] | Ref | 0.87 (0.45, 1.65) | 1.31 (0.98, 1.77) | 1.58 (1.27, 1.98) | 3.04 (2.10, 4.39) |
| P values | | 0.74 | 0.07 | <0.001 | <0.001 |
| **Perinatal mortality (stillbirth or neonatal mortality within the 1st week)** | | | | | |
| n/N (%) | 549/14469 (3.8) | 15/217 (6.9) | 42/708 (5.9) | 16/220 (7.3) | 48/328 (14.6) |
| Multivariable adjusted relative risk[b] | Ref | 1.78 (1.16, 2.71) | 1.57 (1.24, 1.99) | 1.79 (1.38, 2.31) | 3.92 (2.70, 5.68) |
| P values | | <0.01 | <0.001 | <0.001 | <0.001 |
| **Preterm birth (<37 weeks)** | | | | | |
| n/N (%) | 1962/14186 (13.8) | 49/206 (23.8) | 103/684 (15.1) | 44/213 (20.7) | 93/293 (31.7) |
| Multivariable adjusted relative risk[b] | Ref | 1.73 (1.49, 1.99) | 1.13 (0.84, 1.52) | 1.44 (0.84, 2.46) | 2.80 (2.11, 3.71) |
| P values | | <0.001 | 0.42 | 0.19 | <0.001 |
| **Low birthweight (<2500 gm)** | | | | | |
| n/N (%) | 2588/13555 (19.1) | 40/195 (20.5) | 138/615 (22.4) | 56/208 (26.9) | 118/286 (41.3) |
| Multivariable adjusted relative risk[b] | Ref | 1.36 (1.19, 1.55) | 1.39 (1.19, 1.62) | 1.65 (1.29, 2.10) | 2.86 (2.18, 3.76) |
| P values | | <0.001 | <0.001 | <0.001 | <0.001 |
| **Small for gestational age (<10th centile)** | | | | | |
| n/N (%) | 3564/13516 (26.4) | 38/195 (19.5) | 176/614 (28.7) | 69/208 (33.2) | 112/284 (39.4) |

| | No HDP | Chronic hypertension only | Gestational hypertension | Pre-eclampsia (PE) without severe features | PE with severe features |
|---|---|---|---|---|---|
| Multivariable adjusted relative risk[b] | Ref | 0.97 (0.89, 1.07) | 1.28 (1.13, 1.43) | 1.52 (1.19, 1.93) | 1.83 (1.39, 2.41) |
| P values | | 0.55 | <0.001 | <0.001 | <0.001 |
| **Possible severe bacterial infection** | | | | | |
| n/N (%) | 1520/12698 (12.0) | 21/184 (11.4) | 63/616 (10.2) | 20/186 (10.8) | 35/276 (12.7) |
| Multivariable adjusted relative risk[b] | Ref | 1.16 (0.87, 1.55) | 1.00 (0.83, 1.21) | 1.18 (0.99, 1.42) | 1.27 (0.79, 2.01) |
| P values | | 0.31 | 0.99 | 0.06 | 0.31 |

[a]The analytic population was defined as women enrolled in PRISMA till 30th October 2025 who had completed pregnancy outcomes after 20 weeks of gestation and had HDP information available. Within the analytic population, stillbirth was assessed among all births with signs of life information available at birth. Neonatal mortality was assessed among livebirths who were followed in the first 28 days of life and had death information available during that period. Preterm birth, low birthweight, and small for gestational age were assessed among live births for whom respective outcome information was available at birth. Possible severe bacterial infection was assessed among neonates followed for the first 28 days of life for whom IMCI criteria-based PSBI outcome information was available.

[b]Estimates are from mixed-effect generalized linear models for the Poisson family with log link, with robust variance standard error and random effects for study sites and pregnancy ID, adjusted for maternal age categories (<20 years, 20-34 years, 35+ years, missing), mother had 10 or less years of education (yes/no), mother has paid employment (yes/no/missing), early pregnancy mother’s nutritional status (underweight (BMI<18.5), normal (BMI 18.5-24.9), overweight (BMI 25-30), obese (BMI>30), missing), mother’s height <155 cm (yes/no/missing), household smoking status (yes/no/missing) and wealth quintiles.

**eTable 4.** Sensitivity analyses for the associations between hypertensive disorders of pregnancy and maternal, perinatal, and neonatal outcomes among singleton pregnancies [a]

| | Multivariable adjusted relative risk (95% CI)[b] | | | | |
|---|---|---|---|---|---|
| | No hypertensive disorders of pregnancy (HDP) | Chronic hypertension only | Gestational hypertension | Pre-eclampsia (PE) without severe features (new onset or superimposed) | PE with severe features |
| Pre-term delivery (<37 weeks) | Ref | 1.81 (1.57, 2.09) | 1.22 (0.93, 1.60) | 1.24 (0.73, 2.14) | 3.09 (2.11, 4.51) |
| Cesarean section | Ref | 1.43 (1.13, 1.81) | 1.18 (1.01, 1.38) | 1.66 (1.52, 1.81) | 1.75 (1.43, 2.12) |
| Post-partum haemorrhage | Ref | 1.51 (1.07, 2.14) | 1.23 (0.97, 1.57) | 1.96 (1.61, 2.40) | 1.82 (1.27, 2.59) |
| Moderate to severe anaemia at 6 weeks | Ref | 1.12 (0.81, 1.55) | 0.95 (0.82, 1.10) | 1.13 (0.69, 1.83) | 1.42 (1.11, 1.79) |
| Depression at 6 weeks | Ref | 1.12 (0.58, 2.17) | 0.94 (0.49, 1.82) | 1.38 (0.61, 3.11) | 1.58 (0.74, 3.41) |
| Stillbirth | Ref | 2.57 (1.64, 4.01) | 1.92 (1.55, 2.37) | 2.36 (1.60, 3.49) | 4.89 (2.48, 9.68) |
| Neonatal mortality | Ref | 0.58 (0.25, 1.31) | 1.62 (1.14, 2.29) | 1.87 (1.47, 2.38) | 3.65 (2.68, 4.96) |
| Perinatal mortality | Ref | 1.88 (1.45, 2.43) | 1.75 (1.37, 2.24) | 2.08 (1.56, 2.77) | 4.34 (2.81, 6.71) |
| Preterm birth (<37 weeks) | Ref | 1.71 (1.44, 2.01) | 1.16 (0.82, 1.65) | 1.26 (0.62, 2.54) | 3.11 (2.19, 4.44) |
| Low birthweight (<2500 gm) | Ref | 1.21 (0.98, 1.49) | 1.41 (1.23, 1.59) | 1.43 (1.12, 1.81) | 2.96 (2.14, 4.09) |
| Small for gestational age (<$10^{th}$ percentile) | Ref | 0.95 (0.85, 1.05) | 1.25 (1.15, 1.36) | 1.42 (1.17, 1.72) | 1.79 (1.32, 2.43) |
| Possible severe bacterial infection | Ref | 1.09 (0.89, 1.34) | 1.04 (0.88, 1.22) | 1.34 (1.11, 1.62) | 1.29 (0.85, 1.97) |

[a]Excluded 273 pregnancies with multiple gestations. The analytic population was defined as women enrolled in PRISMA till 30th October 2025 who had had singleton pregnancy, completed pregnancy outcomes after 20 weeks of gestation and had HDP information available. Within the analytic population, we assessed preterm delivery among completed pregnancies with available gestational age at birth data; cesarean section among completed pregnancies with available mode of delivery information; postpartum hemorrhage, moderate to severe anemia, and depression were assessed among women who were followed for 6 weeks postpartum and for whom respective outcome information was available. Stillbirth was assessed among all births with signs of life information available at birth. Neonatal mortality was assessed among livebirths who were followed in the first 28 days of life and had death information available during that period. Preterm birth, low birthweight, and small for gestational age were assessed among livebirths for

whom respective outcome information was available at birth. Possible severe bacterial infection was assessed among neonates followed for the first 28 days of life for whom IMCI criteria-based PSBI outcome information was available.

[b]Estimates are from mixed-effect generalized linear models for the Poisson family with log link, with robust variance standard error and random effects for study sites, adjusted for maternal age categories (<20 years, 20-34 years, 35+ years, missing), mother had 10 or less years of education (yes/no), mother has paid employment (yes/no/missing), early pregnancy mother’s nutritional status (underweight (BMI<18.5), normal (BMI 18.5-24.9), overweight (BMI 25-30), obese (BMI>30), missing), mother’s height <155 cm (yes/no/missing), household smoking status (yes/no/missing) and wealth quintiles.

**

**eTable 5.** Effect modifications for the associations between hypertensive disorders of pregnancy with maternal outcomes by Asian and African sites[a]

| | Multivariable adjusted relative risk (95%CI)[b] | | | | |
|---|---|---|---|---|---|
| | Chronic hypertension only | Gestational hypertension | Pre-eclampsia (PE) without severe features (new onset or superimposed) | PE with severe features | P value for effect modification |
| **Pre-term delivery (<37 weeks)** | | | | | |
| African sites | 2.62 (1.56, 4.39) | 1.15 (0.79, 1.66) | 2.59 (1.71, 3.95) | 4.03 (3.12, 5.19) | |
| Asian sites | 1.53 (1.11, 2.11) | 1.27 (1.02, 1.58) | 0.99 (0.63, 1.56) | 2.27 (1.67, 3.07) | <0.001 |
| **Cesarean section** | | | | | |
| African sites | 1.57 (1.06, 2.32) | 1.06 (0.84, 1.35) | 2.06 (1.56, 2.71) | 1.78 (1.42, 2.22) | |
| Asian sites | 1.40 (1.11, 1.77) | 1.28 (1.09, 1.51) | 1.61 (1.23, 2.11) | 1.80 (1.40, 2.31) | 0.45 |
| **Post-partum haemorrhage** | | | | | |
| African sites | 1.27 (0.72, 2.26) | 1.01 (0.73, 1.38) | 2.09 (1.48, 2.98) | 1.83 (1.38, 2.43) | |
| Asian sites | 1.84 (1.33, 2.53) | 1.44 (1.13, 1.82) | 2.06 (1.42, 2.98) | 2.19 (1.55, 3.08) | 0.30 |
| **Moderate to severe anaemia at 6 weeks** | | | | | |
| African sites | 1.33 (0.79, 2.21) | 0.97 (0.74, 1.28) | 1.36 (0.91, 2.05) | 1.49 (1.12, 1.98) | |
| Asian sites | 0.79 (0.48, 1.31) | 0.86 (0.64, 1.16) | 0.59 (0.29, 1.18) | 1.35 (0.87, 2.07) | 0.14 |
| **Depression at 6 weeks** | | | | | |
| African sites | 0.98 (0.13, 7.09) | 0.78 (0.29, 2.11) | Not estimated | 0.94 (0.29, 2.98) | |
| Asian sites | 0.90 (0.22, 3.68) | 0.85 (0.35, 2.09) | 1.98 (0.62, 6.28) | 1.80 (0.57, 5.68) | 0.27 |

[a]The analytic population was defined as women enrolled in PRISMA till 30th October 2025 who had completed pregnancy outcomes after 20 weeks of gestation and had HDP information available. Within the analytic population, we assessed preterm delivery among completed pregnancies with available gestational age at birth data; cesarean section among completed pregnancies with available mode of delivery information; postpartum hemorrhage, moderate to severe anemia, and depression were assessed among women who were followed for 6 weeks postpartum and for whom respective outcome information was available.

[b]Estimates are from mixed-effect generalized linear models for the Poisson family with log link, and random effects for pregnancy ID, adjusted for maternal age categories (<20 years, 20-34 years, 35+ years, missing), mother had 10 or less years of education (yes/no), mother has paid employment

(yes/no/missing), early pregnancy mother’s nutritional status (underweight (BMI<18.5), normal (BMI 18.5-24.9), overweight (BMI 25-30), obese (BMI>30), missing), mother’s height <155 cm (yes/no/missing), household smoking status (yes/no/missing) and wealth quintiles.

**eTable 6.** Effect modifications for the associations between hypertensive disorders of pregnancy with perinatal and neonatal outcomes up by Asian and African sites[a]

| | Multivariable adjusted relative risk (95% CI)[b] | | | | |
|---|---|---|---|---|---|
| | Chronic hypertension only | Gestational hypertension | Pre-eclampsia without severe features | PE with severe features | P values from likelihood ratio tests |
| **Stillbirth** | | | | | |
| African sites | 3.64 (1.56, 8.51) | 2.31 (1.37, 3.87) | 2.38 (1.03, 5.51) | 4.95 (3.17, 7.80) | |
| Asian sites | 1.55 (0.63, 3.85) | 1.41 (0.78, 2.55) | 1.63 (0.59, 4.46) | 3.94 (2.03, 7.62) | 0.47 |
| **Neonatal mortality** | | | | | |
| African sites | 2.26 (0.52, 9.85) | 1.41 (0.56, 3.57) | 2.55 (0.78, 8.43) | 4.46 (2.20, 9.04) | |
| Asian sites | 0.51 (0.12, 2.16) | 1.35 (0.76, 2.41) | 1.63 (0.64, 4.13) | 1.88 (0.75, 4.78) | 0.38 |
| **Perinatal mortality (stillbirth and neonatal mortality within 1st week)** | | | | | |
| African sites | 3.30 (1.58, 6.89) | 1.93 (1.21, 3.09) | 2.28 (1.11, 4.72) | 4.79 (3.25, 7.07) | |
| Asian sites | 1.14 (0.53, 2.45) | 1.39 (0.89, 2.15) | 1.69 (0.82, 3.48) | 2.94 (1.69, 5.12) | 0.16 |
| **Preterm birth (<37 weeks)** | | | | | |
| African sites | 2.48 (1.42, 4.31) | 1.03 (0.69, 1.54) | 3.03 (2.02, 4.54) | 3.52 (2.64, 4.69) | |
| Asian sites | 1.49 (1.06, 2.09) | 1.21 (0.96, 1.52) | 0.99 (0.63, 1.57) | 2.30 (1.68, 3.16) | <0.001 |
| **Low birthweight (<2500 gm)** | | | | | |
| African sites | 1.62 (0.89, 2.94) | 1.59 (1.18, 2.12) | 2.13 (1.42, 3.20) | 3.81 (3.00, 4.83) | |
| Asian sites | 1.23 (0.85, 1.79) | 1.31 (1.05, 1.62) | 1.51 (1.06, 2.15) | 2.00 (1.46, 2.74) | <0.01 |
| **Small for gestational age (<10th centile)** | | | | | |
| African sites | 1.07 (0.62, 1.84) | 1.29 (1.02, 1.63) | 1.65 (1.17, 2.31) | 2.21 (1.76, 2.78) | |
| Asian sites | 0.91 (0.61, 1.34) | 1.24 (1.02, 1.52) | 1.40 (1.00, 1.95) | 1.23 (0.85, 1.76) | 0.08 |
| **Possible severe bacterial infection** | | | | | |
| African sites | 1.50 (0.66, 3.37) | 0.92 (0.58, 1.46) | 1.51 (0.81, 2.84) | 1.18 (0.71, 1.99) | |
| Asian sites | 0.85 (0.51, 1.42) | 0.94 (0.69, 1.28) | 0.81 (0.43, 1.51) | 1.41 (0.91, 2.20) | 0.49 |

[a]The analytic population was defined as women enrolled in PRISMA till 30th October 2025 who had completed pregnancy outcomes after 20 weeks of gestation and had HDP information available. Within

the analytic population, stillbirth was assessed among all births with signs of life information available at birth. Neonatal mortality was assessed among livebirths who were followed in the first 28 days of life and had death information available during that period. Preterm birth, low birthweight, and small for gestational age were assessed among live births for whom respective outcome information was available at birth. Possible severe bacterial infection was assessed among neonates followed for the first 28 days of life for whom IMCI criteria-based PSBI outcome information was available.

[b]Estimates are from mixed-effect generalized linear models for the Poisson family with log link and random effects for pregnancy ID, adjusted for maternal age categories (<20 years, 20-34 years, 35+ years, missing), mother had 10 or less years of education (yes/no), mother has paid employment (yes/no/missing), early pregnancy mother’s nutritional status (underweight (BMI<18.5), normal (BMI 18.5-24.9), overweight (BMI 25-30), obese (BMI>30), missing), mother’s height <155 cm (yes/no/missing), household smoking status (yes/no/missing) and wealth quintiles.

**eTable 7.** Sensitivity analyses for the associations between the timing of onset of pre-eclampsia (with or without severe features) with maternal, perinatal, and neonatal outcomes among singleton pregnancies [a]

| | Multivariable adjusted relative risk (95% CI)[b] | |
|---|---|---|
| | **≥34 weeks** | **<34 weeks** |
| Pre-term delivery (<37 weeks) | Ref | 4.04 (3.04, 5.36) |
| Caesarean section | Ref | 1.02 (0.77, 1.33) |
| Post-partum haemorrhage | Ref | 0.92 (0.73, 1.16) |
| Moderate to severe anaemia at 6 weeks | Ref | 1.82 (1.19, 2.77) |
| Depression at 6 weeks | Ref | 3.04 (0.56, 16.04) |
| Stillbirth | Ref | 7.42 (3.68, 14.94) |
| Neonatal mortality | Ref | 5.06 (1.53, 16.70) |
| Perinatal mortality | Ref | 6.65 (3.04, 14.49) |
| Preterm birth (<37 weeks) | Ref | 3.59 (2.41, 5.37) |
| Low birthweight (<2500 gm) | Ref | 2.26 (1.61, 3.17) |
| Small for gestational age ($<10^{th}$ percentile) | Ref | 1.23 (0.79, 1.91) |
| Possible severe bacterial infection | Ref | 1.03 (0.57, 1.89) |

[a]Excluded 273 pregnancies with multiple gestations. [b]Estimates are from mixed-effect generalized linear models for the Poisson family with log link, with robust variance standard error and random effects for study sites, adjusted for maternal age categories (<20 years, 20-34 years, 35+ years, missing), mother had 10 or less years of education (yes/no), mother has paid employment (yes/no/missing), early pregnancy mother’s nutritional status (underweight (BMI<18.5), normal (BMI 18.5-24.9), overweight (BMI 25-30), obese (BMI>30), missing), mother’s height <155 cm (yes/no/missing), household smoking status (yes/no/missing) and wealth quintiles.

**eTable 8.** Effect modifications for the associations between the timing of onset of pre-eclampsia with or without severe features with maternal, perinatal, and neonatal outcomes by Asian and African sites

| | Multivariable adjusted relative risk (95% CI) (reference: late-onset ≥34 Weeks )[a] | | P values from likelihood ratio tests |
|---|---|---|---|
| | African sites | Asian sites | |
| Preterm delivery (<37 weeks) | 4.65 (3.05, 7.09) | 3.01 (1.78, 5.16) | 0.21 |
| Cesarean section | 1.12 (0.72, 1.74) | 1.01 (0.64, 1.61) | 0.76 |
| Post-partum haemorrhage | 1.20 (0.68, 2.10) | 0.96 (0.51, 1.81) | 0.61 |
| Moderate to severe anaemia at 6 weeks | 1.52 (0.85, 2.70) | 1.65 (0.69, 3.99) | 0.87 |
| Depression at 6 weeks | 3.03 (0.26, 35.23) | 2.76 (0.41, 18.52) | 0.95 |
| Stillbirth | 8.40 (3.89, 18.11) | 5.47 (1.84, 16.23) | 0.52 |
| Neonatal mortality | 12.36 (3.44, 44.28) | 0.69 (0.08, 6.21) | 0.01 |
| Perinatal mortality (stillbirth and neonatal mortality within 1st week) | 10.02 (5.06, 19.82) | 2.64 (1.06, 6.62) | 0.02 |
| Preterm birth (<37 weeks) | 4.32 (2.67, 6.99) | 2.62 (1.45, 4.73) | 0.19 |
| Low birthweight (<2500 gm) | 2.57 (1.61, 4.09) | 1.71 (0.97, 3.02) | 0.27 |
| Small for gestational age (<10th centile) | 1.22 (0.71, 2.11) | 1.13 (0.57, 2.19) | 0.84 |
| Possible severe bacterial infection | 0.61 (0.14, 2.63) | 1.38 (0.49, 3.85) | 0.36 |

[a]Estimates are from mixed-effect generalized linear models for the Poisson family with log link, random effect for pregnancy ID, adjusted for maternal age categories (<20 years, 20-34 years, 35+ years, missing), mother had 10 or less years of education (yes/no), mother has paid employment (yes/no/missing), early pregnancy mother’s nutritional status (underweight (BMI<18.5), normal (BMI 18.5-24.9), overweight (BMI 25-30), obese (BMI>30), missing), mother’s height <155 cm (yes/no/missing), household smoking status (yes/no/missing) and wealth quintiles.
